# Widefield handheld confocal scanning laser ophthalmoscopy for retinal disease screening

**DOI:** 10.64898/2026.12.14.26351627

**Authors:** Claire Y. Li, Christian Viehland, Amit Narawane, Franklin Wei, Angela S. Li, Robert Trout, Julia S. Foust, Du Tran-Viet, Neeru Sarin, Ryan Imperio, Syeda Fatima Abid, Xi Chen, Cynthia A. Toth, Al-Hafeez Dhalla

## Abstract

Current handheld retinal imaging modalities remain limited by glare, small pupil size, and challenges in pediatric and point-of-care use. We developed a widefield, handheld, confocal scanning laser ophthalmoscope (WiSLO) designed for both contact and noncontact retinal imaging. The system employs a polarization-based glare rejection scheme and achieves fields of view of 128 degrees in contact mode and 64 degrees in noncontact mode. The WiSLO was evaluated in two pilot feasibility studies at the Duke Eye Center. In the noncontact study, 10 adult subjects were imaged with both WiSLO and a noncontact commercial handheld fundus camera. In the contact study, 6 healthy adult controls and 6 pediatric subjects undergoing examination under anesthesia were imaged with WiSLO and a contact commercial handheld fundus camera. WiSLO successfully acquired gradable retinal images across a range of clinically relevant conditions, including small pupils, cataract, and pseudophakia, with no adverse events throughout all imaging sessions. In adult noncontact imaging, WiSLO visualized retinal vasculature and pathology including retinoschisis, vascular abnormalities, hemorrhages, and floaters. In pediatric contact imaging, WiSLO captured widefield views of retinal detachments, laser scars, peripheral vasculature, and Coat’s Disease-associated exudation. The WiSLO demonstrated fewer glare and haze artifacts than the commercial fundus cameras but captured fewer small retinal exudates. Healthy maculae could be identified by a bowtie artifact due to the use of polarized light. These results demonstrate the feasibility of the WiSLO in adult and pediatric imaging and support its potential as a portable platform for telemedicine and pediatric screening applications.

**One Sentence Summary:** The WiSLO is a widefield, handheld, confocal scanning laser ophthalmoscope that has demonstrated potential as a portable retinal screening platform.

## INTRODUCTION

Vision-threatening retinal diseases remain a major global health burden, with early detection serving as the most effective strategy to prevent irreversible vision loss. Retinal disease burden is high in both adult and pediatric patients. Diabetic retinopathy (DR), a microvascular complication of diabetes mellitus (DM), is the leading cause of blindness among working-age adults worldwide, affecting an estimated 100 million individuals.(*1–3*) Despite its severity, DR is highly treatable when identified early, with timely detection and intervention reducing the risk of vision loss by up to 95%.(*4–7*) While current recommendations state that all diabetic patients should receive annual comprehensive eye exams to screen for DR, patient compliance with eye exams is low, often reported as under 50%.(*4, 7–10*) Rates are particularly low for patients without insurance, in low socioeconomic conditions, and with limited access to appropriate care.(*7, 9–12*)

In parallel, pediatric retinal diseases such as retinopathy of prematurity (ROP) also require early detection to initiate timely and appropriate treatment.(*13, 14*) However, infants and young children are unable to communicate visual symptoms, making identification of disease particularly difficult. Performing a comprehensive eye exam in children and infants can also present a challenge due to limited cooperation and the need for trained pediatric ophthalmologists, which can restrict care to centralized tertiary care hospitals.

DR and ROP represent two distinct yet critical clinical challenges that underscore the need for accessible, high-quality retinal imaging technologies across diverse patient populations. Current retinal screening strategies for both diseases increasingly rely on handheld fundus cameras (HFCs). For DR, screening requirements can be met either through in-person eye exams or, as is becoming increasingly common, through telemedicine workflows in which technicians acquire fundus photographs using HFCs in community clinics or patients’ homes, with remote interpretation by ophthalmologists.(*15–18*) While this approach has expanded access, particularly for underserved populations, image quality remains a major limitation. Reported gradability rates for non-mydriatic HFC imaging vary widely (8–94%), with real-world performance often lower than controlled clinical studies.(*19–23*) The primary causes of poor image quality include glare from corneal and iris reflections induced by white-light flash illumination, vignetting due to limited pupil size or misalignment, and media opacities such as cataracts. These issues are exacerbated in handheld, non-mydriatic settings where precise alignment is difficult. Although modern fundus cameras attempt to mitigate glare using optical strategies such as Gullstrand’s separation of pupils principle(*24*), these approaches are less effective in small, nondilated pupils and variable field conditions. As a result, a substantial fraction of images is ungradable, reducing the effective sensitivity of DR screening programs well below reported values based only on gradable images.

Widefield handheld fundus cameras, such as the RetCam (RetCam Envision, Natus Sensory Inc., Schaumberg, IL) are often used in pediatric applications such as ROP screening, but their existing limitations are compounded by patient-specific challenges. Fundus cameras use a bright white stimulus that can induce discomfort, aversion responses, and physiological stress in infants, with potential downstream effects on neurodevelopment.(*25–32*) While near-infrared handheld OCT (HH-OCT) has the potential to offer improved tolerability and has advanced understanding of pediatric retinal disease,(*32–35*) there are currently no commercially available HH-OCT systems. Moreover, the Bioptigen Envisu, a now discontinued spectral domain HH-OCT system, had its clinical utility is constrained by slow acquisition speeds, motion artifacts, limited field of view, and complex alignment requirements.(*36*) Consequently, HH-OCT is often restricted to use under anesthesia rather than for routine bedside screening. Across both DR and ROP applications, these limitations highlight a critical gap in current retinal imaging technologies.

Many of the drawbacks of the existing commercial systems described above can be addressed through the use of a confocal scanning laser ophthalmoscope (cSLO). cSLO is a point-scanning retinal imaging modality that offers several intrinsic advantages for retinal imaging, including rejection of out-of-plane light, fewer imaging artifacts, and improved ability to image through small pupils. While cSLO is used in some commercial systems, such as the Optomap (Optos Inc., Dunfermline, Scotland), there are currently no commercially available handheld cSLO systems, limiting its accessibility for point-of-care and pediatric applications.

In this work, we present a custom widefield, handheld, dual-mode cSLO device (WiSLO). The WiSLO achieves a 128-degree field-of-view in contact imaging and a 64-degree field-of-view in noncontact imaging (using the “eye angle” definition of FOV that is common for widefield systems).(*37*) The system is packaged into a portable engine that can be mobilized to different clinical spaces, including ambulatory clinics and operating rooms.

The objectives of this study were to (1) evaluate the feasibility of WiSLO for retinal imaging in adult and pediatric subjects and (2) compare WiSLO imaging to commercial handheld fundus cameras in terms of image quality and visualization of retinal pathologies. Through these studies, we aim to establish handheld cSLO as a promising approach for accessible, high-quality retinal screening.

## RESULTS

### System Overview

The WiSLO is a portable scanning laser ophthalmoscopy system capable of both contact and noncontact retinal imaging. An overview of the final system design and representative images captured with the system are shown in Figure 1.

**Figure 1.**
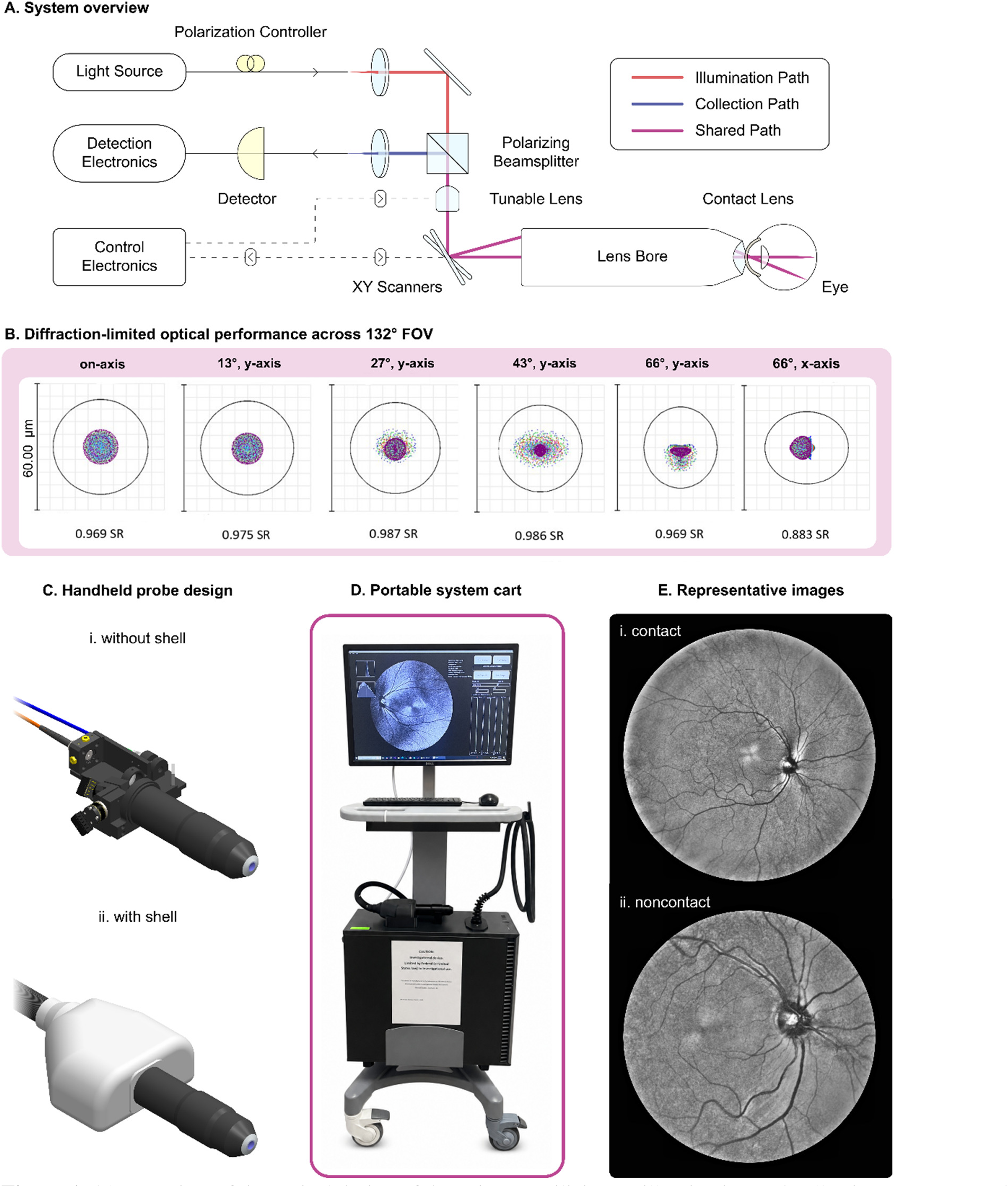
**(a)** Overview of the optical design of the WiSLO, utilizing an illumination and collection arm separated by a polarizing beamsplitter. The final relay optic is a lens designed to make direct contact with the cornea during widefield contact imaging. **(b)** Simulated optical spot diagrams for an emmetropic eye. The maximum theoretical field of view for the system is 132 degrees as measured from the center of the eye. **(c)** Renders of the handheld probe. (i) without the shell, revealing the optomechanical design, and (ii) with the shell. **(d)** Image of the cart mounted on a portable computer chassis for transportation to clinical environments. **(e)** Representative images from a healthy adult volunteer being imaged by the WiSLO in (i) contact and (ii) noncontact mode. The images were obtained on the same eye in two separate imaging sessions.

### Noncontact imaging

The WiSLO in noncontact mode was evaluated against the Pictor Plus, a commercial handheld, noncontact fundus camera (Volk Optical Inc., Mentor, OH). Ten adult subjects were imaged in both eyes using both systems. After thse imaging session, subjects completed a Likert scale questionnaire on system comfort.

All images for ten adult subjects, ranging from their twenties to sixties, were successfully captured with no adverse events throughout all imaging sessions. Subject pupil diameter ranged from 2.5 to 8 mm. In Figure 2, we show representative images from our system for noncontact imaging next to images captured by the Pictor Plus.

**Figure 2.**
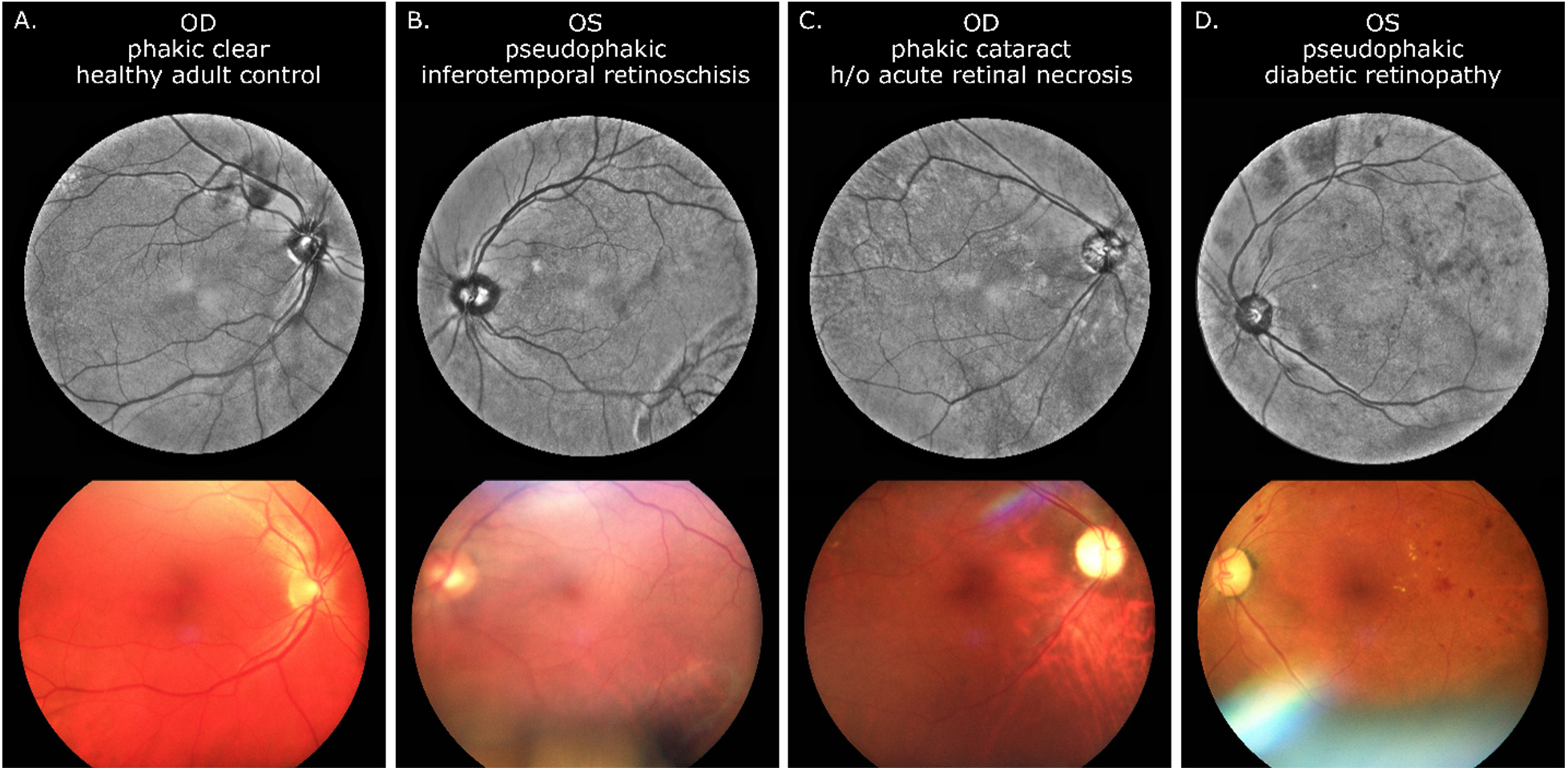
Representative results from the noncontact imaging study comparing WiSLO images (top) to Pictor Plus images (bottom). WiSLO images have an external scan angle of 46 degrees and were processed following our custom pipeline (Methods). Pictor Plus frames are reported as having a 40-degree FOV and were selected by an ophthalmologist as the best capture out of the four obtained per eye. **(a)** Healthy, phakic clear, adult control in their forties, self-reported experiencing floaters. Pupil diameter = 4 mm. **(b)** Pseudophakic subject in their sixties with diabetes mellitus and inferotemporal retinoschisis. Pupil diameter = 8 mm. **(c)** Phakic cataract subject in their fifties with a history of acute retinal necrosis and related retinal detachment. Pupil diameter = 4 mm. **(d)** Pseudophakic subject in their sixties with non-proliferative diabetic retinopathy showing hemorrhages, microaneurysms, intraretinal microvascular abnormalities, and exudates. Pupil diameter = 5.5 mm. Note the bowtie artifact located at the healthy fovea of the retinal images from the WiSLO (a, b, c) and lacking in the diabetic macula (d).

Out of the twenty adult eyes imaged, there were three cataracts and seven pseudophakic eyes. All were imaged successfully by the WiSLO and were able to produce a gradable image. Our results show that the WiSLO can readily image an array of pathologies in noncontact mode. For instance, in the healthy eye, a floater can be seen as a shadowy artifact near the optic nerve head (Fig. 2a, top). Floaters were easily distinguishable from intraretinal pathologies upon review of the WiSLO video playback (Movie S1). For the subject in their sixties with an inferotemporal retinoschisis, the WiSLO can visualize a portion of the retinoschisis (Fig. 2b, top). The corresponding Pictor Plus image (Fig. 2b, bottom) has an inferiorly decentered field of view and can also visualize the retinoschisis through a change in color. For the subject in their fifties, the WiSLO image demonstrates narrowing and straightening of the vessels, a macula that appears temporally dragged, and optic nerve head cupping. The cupping is not visualized in the Pictor Plus image, as the entire nerve head appears bright (Fig. 2c). For the subject in their sixties with diabetic retinopathy, dot and blot hemorrhages can be seen in the images of both the WiSLO and the Pictor Plus (Fig. 2d). The Pictor Plus image has a large artifact inferiorly that obstructs view of the inferior vasculature. However, the Pictor Plus also displays small exudates near the macula that are not visualized in the WiSLO image.

The results of the Likert-scale questionnaire (Table 1) show that nine out of ten of the adult subjects preferred the brightness of the WiSLO, and one had no preference. On the other hand, only three of the ten preferred the WiSLO for closeness of the probe to the eye, and overall, five out of the ten subjects would prefer to be imaged by the WiSLO over the Pictor Plus.

**Table 1.** Comfort results for WiSLO in noncontact mode versus the Pictor Plus (n=10).

| **Question** | **Strongly Pictor** | **Somewhat Pictor** | **No Preference** | **Somewhat WiSLO** | **Strongly WiSLO** |
|---|---|---|---|---|---|
| Compared to each other, I prefer the brightness level of: | 0 | 0 | 1 | 2 | 7 |
| Compared to each other, I prefer the closeness level of: | 5 | 1 | 1 | 2 | 1 |
| Compared to each other, I prefer the overall comfort level of: | 3 | 3 | 0 | 2 | 2 |
| Overall, if I had to get fundus imaging done, I prefer to be imaged with: | 4 | 0 | 1 | 2 | 3 |

### Contact imaging

To validate the safety of the probe, we first captured contact images using the WiSLO system for six healthy adult volunteers, ranging from their twenties to fifties. There were no adverse events or safety concerns throughout all imaging sessions. We show the WiSLO contact image of a healthy adult control in their forties (Figure 3a). The noncontact image from the same subject is overlaid, with its margin as a magenta dashed line for field-of-view comparison (Figure 3b). The noncontact and contact images were obtained in two separate imaging sessions.

**Figure 3.**
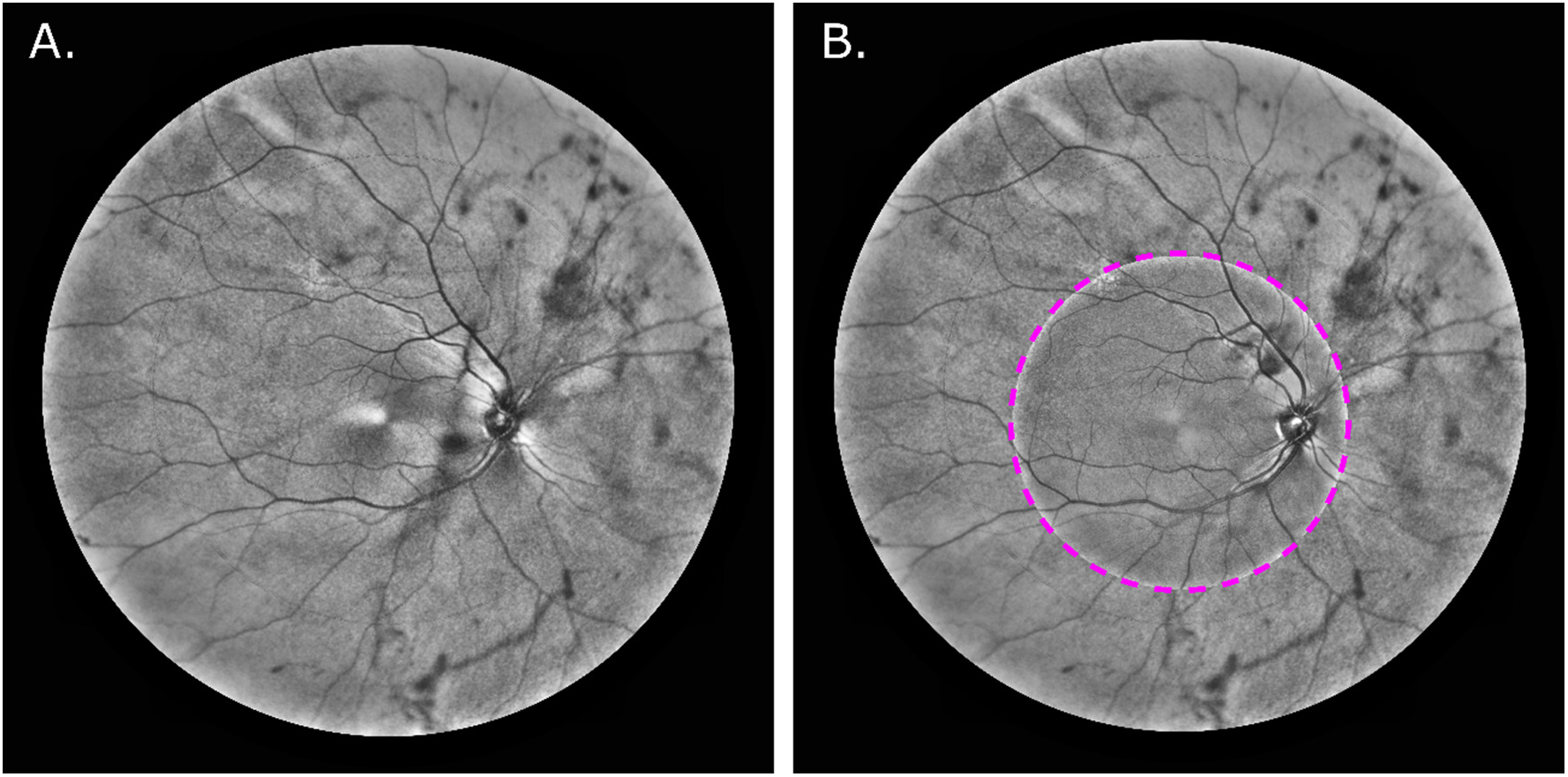
Representative contact imaging results for a healthy, phakic clear, adult control in their forties. **(a)** Processed contact image demonstrating a 128-degree field-of-view. Pupil diameter during contact imaging was 4.5 mm. Subject self-reported experiencing floaters. A bowtie artifact is also visible at the fovea. **(b)** Noncontact image from the same subject overlaid on the contact image. The noncontact field-of-view is 64 degrees and is demarcated by the dashed magenta circle. Pupil diameter during noncontact imaging was 4 mm.

For the pediatric arm of the study, WiSLO images were successfully captured for eleven out of twelve eyes across six subjects undergoing Examination Under Anesthesia (EUA), all aged between six and seventeen years, with no adverse events. The unsuccessful capture had a total retinal detachment, and the images lacked the retinal features for registration. For the RetCam, images were attempted as part of the standard of care on eleven out of twelve eyes and successfully captured for nine out of eleven eyes. RetCam imaging was not attempted for one eye, as the pupil size was deemed too small. The twelve eyes had pupil sizes ranging from 1 to 9 mm in diameter. Of the six subjects, there were three retinal detachments, two with a history of retinal detachment repair, three with a history of ROP, and one subject with Coat’s Disease. Representative results from these imaging sessions are shown in Figure 4, along with RetCam images from the EUA.

**Figure 4.**
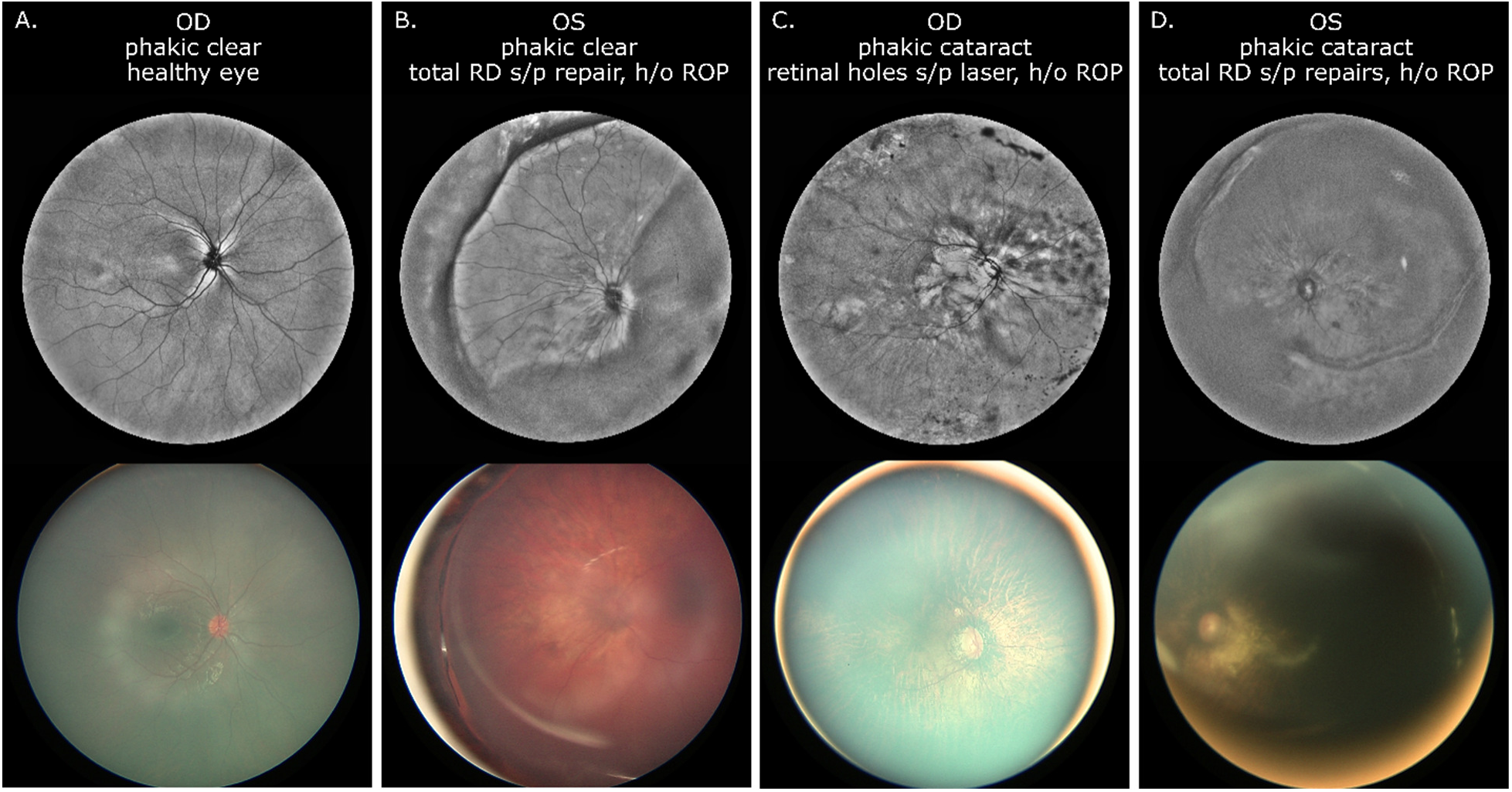
Representative results from pediatric contact imaging comparing WiSLO images (top) to RetCam images (bottom). WiSLO images have a 128-degree field-of-view (eye angle) and were post-processed following the pipeline outlined in the Methods and Figure S2. The RetCam has a 130-degree field of view. **(a)** Phakic clear, healthy eye from a pediatric subject, between 12 and 17 years of age. Pupil diameter = 9 mm. **(b)** Phakic clear eye, subject between 12 and 17 years of age, with history of ROP and now with a partial recurrent retinal detachment (right). Pupil diameter = 8 mm. Subject previously had a scleral buckle (indentation seen on the left), vitrectomy, and silicone oil. The WiSLO probe was aimed nasally. **(c)** OD (phakic cataract, pupil diameter = 4 mm) and **(d)** OS (phakic cataract, pupil diameter = 5 mm) for a subject between 12 and 17 years of age with history of ROP status post laser. OD has scarring from laser. OS has a scleral buckle (upper left), vitrectomy, and silicone oil, and a retinectomy (edge of cut retina on lower right) for treatment of a past retinal detachment.

Out of the twelve pediatric eyes imaged, there were three eyes with cataract. All three were successfully captured by the WiSLO, and two out of three were successfully captured by the RetCam. When imaging retinal detachments with the WiSLO, signal from regions outside the confocal plane is strongly rejected, resulting in a clear image in the attached retinal areas and a loss of signal in the detached region (Fig. 4b and d). Real-time adjustment of the focus plane is shown in Movie S2. Indentation from the scleral buckle is clearly visualized in both imaging modalities, seen nasally in Figure 4b and superotemporally in Figure 4d. In Figure 4c, superior laser scarring can be seen in the WiSLO image, but not in the RetCam. Both modalities suggest peripapillary atrophy.

A demonstration of the extent to which the WiSLO can image via tilting the handheld probe is shown in Figure 5 for a subject with Coat’s Disease, with comparison to the RetCam images. In the WiSLO images, the vasculature can be seen throughout all views. The transition between vascular and avascular retina is also clearly visualized in the temporal view and was verified on the fluorescein angiogram. In contrast, the RetCam images are hazy at the periphery, and the anatomy is difficult to resolve. Exudates are visible throughout the field of view in the WiSLO, although these exudates are seen more clearly in the RetCam images, particularly the inferior view. The full video capture can be seen in Movie S3.

**Figure 5.**
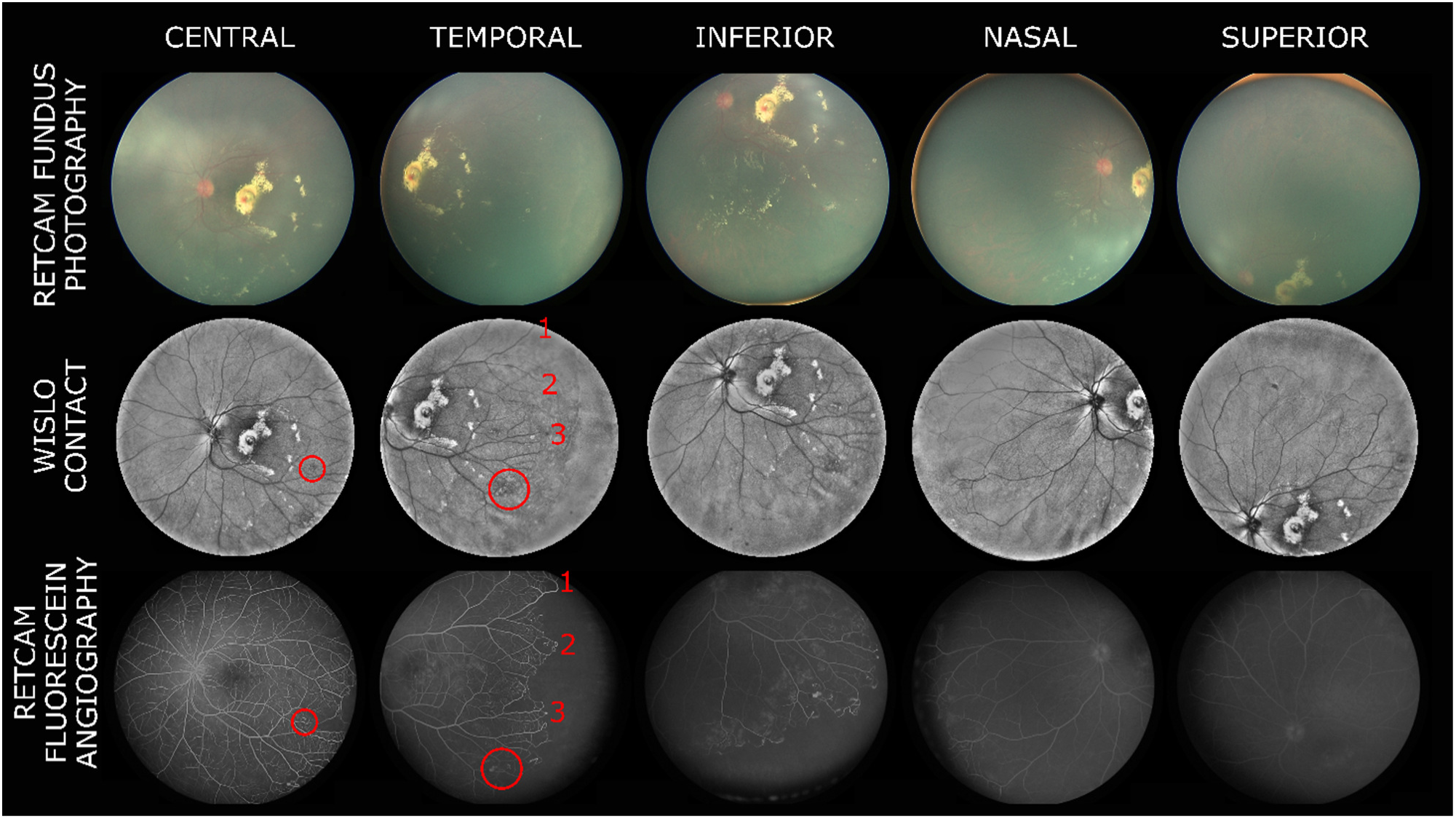
Subject between 12 and 17 years of age with history of Coat’s Disease imaged using (top) RetCam fundus photography, (middle) WiSLO in contact mode, and (bottom) RetCam fluorescein angiography. The eye was phakic clear with pupil diameter = 9 mm. Macular exudates can be seen in both RetCam and WiSLO and indicate that the disease has progressed to Stage 2B.(*38*) The temporal retina is ischemic, and the WiSLO demarcates the end of the vasculature at this margin. Corresponding endpoints between the WiSLO and FA images are labeled numerically. In both the central and temporal views of the WiSLO, areas of neovascularization can be seen, as verified by the fluorescein angiogram. The areas are identified in the red circles.

### Polarization artifact

We noted a bowtie polarization artifact located at the fovea in several WiSLO images. An example is shown in Figure 6. Further analysis of its cause and significance is within the Discussion.

**Figure 6.**
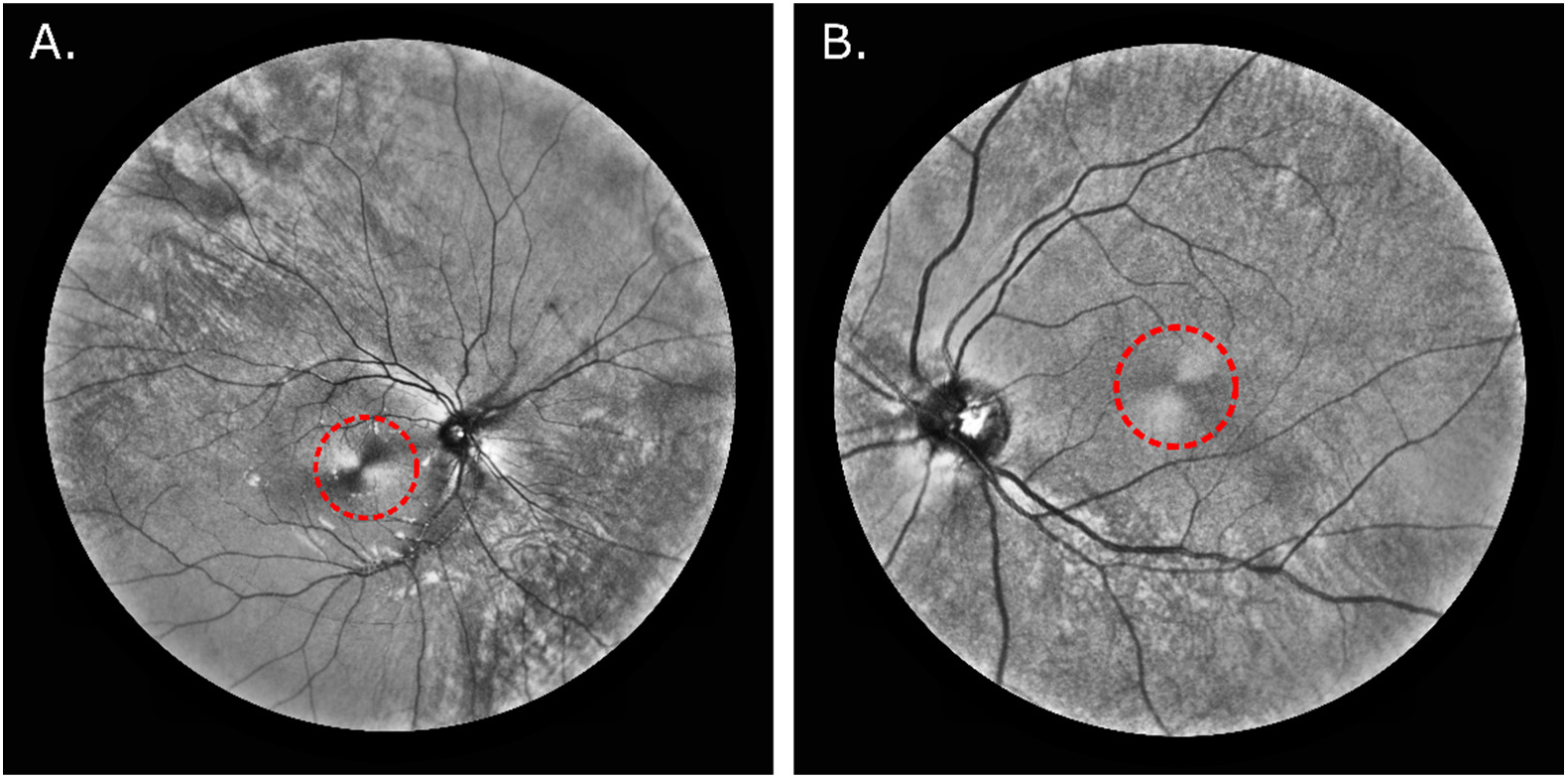
Bowtie polarization artifact, as indicated by the dotted red circle in a (a) contact WiSLO image and (b) noncontact WiSLO image. Both eyes are healthy. The eye in (a) is phakic clear, and the eye in (b) is pseudophakic.

### Grading results

Two clinicians qualitatively graded the WiSLO noncontact and Pictor Plus images, followed by the WiSLO contact and RetCam images (Table 2). In noncontact imaging, the WiSLO noncontact and Pictor images were first presented individually in randomized order, with the two modalities interspersed. Then, the images captured by both modalities for a single subject were presented side-by-side for direct comparison. The WiSLO contact and RetCam images were graded similarly, first as individual images and then side-by-side in randomized order. Graders were instructed to qualitatively evaluate the image across multiple categories, including field of view, ability to visualize anatomical features, and overall image quality. In each category, graders assigned labels of Excellent (E), Acceptable (A), Poor (P), or Ungradable (U). After the two clinicians finished grading, a third clinician, deemed the arbitrator, resolved any discrepancies between the results. The arbitrated results for the individual image grading are shown in Table 2 (noncontact) and Table 3 (contact).

**Table 2.** Noncontact imaging, adjudicated grades (n = 20 eyes, 10 subjects).

| **Outcome** | **WiSLO noncontact<br>(n = 20)** | **Pictor<br>(n = 20)** | ***P* value\*** |
|---|---|---|---|
| Overall image quality, Acceptable or better, % (95% CI) | 100 (83-100) | 65 (41-85) | 0.010 |
| Excellent, n (%) | 19 (95) | 3 (15) |  |
| Acceptable, n (%) | 1 (5) | 10 (50) |  |
| Poor, n (%) | 0 (0) | 6 (30) |  |
| Ungradable, n (%) | 0 (0) | 1 (5) |  |
| Field of view, Acceptable or better, % (95% CI) | 100 (83-100) | 70 (46-88) | 0.012 |
| Excellent, n (%) | 20 (100) | 8 (40) |  |
| Acceptable, n (%) | 0 (0) | 6 (30) |  |
| Poor, n (%) | 0 (0) | 3 (15) |  |
| Ungradable, n (%) | 0 (0) | 3 (15) |  |
| Optic nerve visualization, Acceptable or better, % (95% CI) | 100 (83-100) | 75 (51-91) | 0.063 |
| Excellent, n (%) | 17 (85) | 7 (35) |  |
| Acceptable, n (%) | 3 (15) | 8 (40) |  |
| Poor, n (%) | 0 (0) | 5 (25) |  |
| Ungradable, n (%) | 0 (0) | 0 (0) |  |
| Macula visualization, Acceptable or better, % (95% CI) | 90 (68-99) | 75 (51-91) | 0.063 |
| Excellent, n (%) | 18 (90) | 7 (35) |  |
| Acceptable, n (%) | 0 (0) | 8 (40) |  |
| Poor, n (%) | 2 (10) | 5 (35) |  |
| Ungradable, n (%) | 0 (0) | 0 (0) |  |
| Vasculature visualization, Acceptable or better, % (95% CI) | 100 (83-100) | 60 (36-81) | 0.010 |
| Excellent, n (%) | 20 (100) | 3 (15) |  |
| Acceptable, n (%) | 0 (0) | 9 (45) |  |
| Poor, n (%) | 0 (0) | 7 (35) |  |
| Ungradable, n (%) | 0 (0) | 1 (5) |  |

\*P values come from a Wilcoxon signed-rank test on each subject’s mean paired difference, with grades scored E = 3, A = 2, P = 1, U = 0. They are Holm-adjusted across the 5 domains. The CIs are exact Clopper-Pearson intervals.

**Table 3.** Contact imaging, adjudicated grades (n = 11 eyes, 6 subjects).

| **Outcome** | **WiSLO contact<br>(n = 11)** | **RetCam<br>(n = 11)** | ***P* value\*** |
|---|---|---|---|
| Overall image quality, Acceptable or better, % (95% CI) | 73 (39-94) | 55 (23-83) | 0.75 |
| Excellent, n (%) | 5 (45) | 2 (18) |  |
| Acceptable, n (%) | 3 (27) | 4 (36) |  |
| Poor, n (%) | 2 (18) | 3 (27) |  |
| Ungradable, n (%) | 1 (9) | 2 (18) |  |
| Field of view, Acceptable or better, % (95% CI) | 82 (48-98) | 45 (17-77) | 0.63 |
| Excellent, n (%) | 6 (55) | 2 (18) |  |
| Acceptable, n (%) | 3 (27) | 3 (27) |  |
| Poor, n (%) | 1 (9) | 2 (18) |  |
| Ungradable, n (%) | 1 (9) | 4 (36) |  |
| Optic nerve visualization, Acceptable or better, % (95% CI) | 73 (39-94) | 64 (31-89) | 1.00 |
| Excellent, n (%) | 4 (36) | 2 (18) |  |
| Acceptable, n (%) | 4 (36) | 5 (45) |  |
| Poor, n (%) | 1 (9) | 3 (27) |  |
| Ungradable, n (%) | 2 (18) | 1 (9) |  |
| Macula visualization, Acceptable or better, % (95% CI) | 64 (31-89) | 55 (23-83) | 1.00 |
| Excellent, n (%) | 4 (36) | 2 (18) |  |
| Acceptable, n (%) | 3 (27) | 4 (36) |  |
| Poor, n (%) | 1 (9) | 1 (9) |  |
| Ungradable, n (%) | 3 (27) | 4 (36) |  |
| Vasculature visualization, Acceptable or better, % (95% CI) | 82 (48-98) | 45 (17-77) | 0.63 |
| Excellent, n (%) | 5 (45) | 0 (0) |  |
| Acceptable, n (%) | 4 (36) | 5 (45) |  |
| Poor, n (%) | 1 (9) | 5 (45) |  |
| Ungradable, n (%) | 1 (9) | 1 (9) |  |

\*P values in both tables come from a Wilcoxon signed-rank test on each subject’s mean paired difference, with grades scored E = 3, A = 2, P = 1, U = 0. They are Holm-adjusted across the 5 domains. The CIs are exact Clopper-Pearson intervals. Seven WiSLO captures—six from healthy adult volunteers, and one from an nondilated pediatric subject undergoind EUA—are not included in the table, due to the lack of a paired RetCam counterpart. Of those seven captures, six have Acceptable-or-better overall quality, giving a total of 14/18 eyes (78%; CI 52–94) for WiSLO contact.

Seven WiSLO contact images did not have a RetCam comparator—six from the adult safety cohort, and one pediatric eye that was not dilated enough for RetCam imaging. Out of the adult contact images, five were graded “Excellent,” and one was graded “Poor.” All adult subjects were phakic clear with pupil diameters ranging from 2 mm to 5.5 mm. The pediatric eye was phakic clear with a pupil diameter of 1 mm, and the image was graded “Acceptable.”

In addition to individual grading, the images were also graded side-by-side for direct comparison. The results of the side-by-side grading are shown in Table 4. Lastly, the intergrader agreement between the two initial graders was evaluated using Cohen’s kappa (Table 5).

**Table 4.** Side-by-side preference (WiSLO / comparator / no preference, adjudicated).

| **Domain** | **Noncontact (n=20)** | ***P* Value\*** | **Contact (n=11)** | ***P* Value\*** |
|---|---|---|---|---|
| Image quality | 18 / 0 / 2 | < 0.001 | 8 / 2 / 1 | 0.11 |
| Field of view | 20 / 0 / 0 | < 0.001 | 10 / 1 / 0 | 0.012 |
| Anatomy | 20 / 0 / 0 | < 0.001 | 9 / 1 / 1 | 0.021 |
| Clinical decision-making | 17 / 2 / 1 | < 0.001 | 5 / 3 / 3 | 0.73 |

\*P values are exact binomial tests against a 50:50 split, excluding “no preference.”

**Table 5.** Intergrader agreement before arbitration (% exact agreement / linearly weighted κ, 95% CI)

| **Domain** | **WiSLO noncontact<br>n=20** | **Pictor<br>n=20** | **WiSLO contact<br>n=18** | **RetCam<br>n=11** |
|---|---|---|---|---|
| Overall image quality | 80 / n.e.† (0.92) | 70 / 0.57 (0.26-0.78) | 78 / 0.77 (0.50-0.94) | 73 / 0.74 (0.37-1.00) |
| Field of view | 95 / n.e.† (0.98) | 65 / 0.55 (0.25-0.80) | 67 / 0.68 (0.42-0.85) | 45 / 0.49 (0.00-0.74) |
| Optic nerve visualization | 70 / 0.33 (-0.21-0.71) | 75 / 0.70 (0.43-0.92) | 61 / 0.57 (0.19-0.82) | 36 / 0.14 (0.00-0.39) |
| Macula visualization | 75 / 0.19 (-0.18-0.55) | 70 / 0.66 (0.30-0.89) | 78 / 0.79 (0.47-1.00) | 45 / 0.59 (0.38-0.80) |
| Vasculature visualization | 70 / n.e.† (0.88) | 55 / 0.38 (0.23-0.43) | 94 / 0.93 (0.77-1.00) | 55 / 0.50 (0.13-0.70) |
| Images needing arbitration (≥1 domain) | 13/20 (65%) | 18/20 (90%) | 11/18 (61%) | 11/11 (100%) |

†Kappa is not estimable here because one grader rated every WiSLO noncontact image Excellent. This is the known “kappa paradox”: agreement is high, but kappa collapses to 0 when one rater never varies. Gwet’s AC2 is reported within the parentheses instead. Graders were within one category of each other on at least 90% of images in every cell. The CIs for kappa come from a bootstrap that resamples whole subjects.

## DISCUSSION

Based on the results of these pilot studies, the WiSLO demonstrates the feasibility of a handheld, widefield confocal scanning laser ophthalmoscope as a versatile retinal imaging platform across a range of clinical scenarios. The system was able to successfully acquire both noncontact and contact retinal images in adult and pediatric populations, including in challenging conditions such as small pupil sizes, cataract, and pseudophakia. Importantly, imaging was achieved without pharmacologic pupil dilation, addressing a major limitation of current HFCs that require mydriasis to obtain clinically usable images.

Beyond feasibility, these results highlight several functional advantages of the WiSLO that differentiate it from commercially available HFCs. The combination of confocal detection and polarization-based glare rejection enables improved visualization of retinal structures in the presence of media opacities that commonly degrade image quality in fundus photography systems. In addition, the dual-mode design allows the same device to be used in both a noncontact configuration, which is desirable for patient comfort and rapid screening, and a contact configuration, which enables expanded field-of-view imaging.

Together, these capabilities position the WiSLO as a potential solution to key limitations in current retinal imaging workflows, particularly in telemedicine and pediatric care settings where portability, ease of use, and robustness to variable imaging conditions are critical. The following sections examine these findings in greater detail, with a focus on clinical applicability, comparison to existing technologies, and remaining limitations of the system.

### Applicability in clinical settings

#### Noncontact mode

Our results show that the WiSLO can readily image an array of pathologies in noncontact mode. The retinal vasculature is clearly visualized throughout the entire field of view, as shown in Figure 2. Changes that point to pathology, including straightening (Fig. 2c) or microaneurysms (Fig. 2d) of vessels, can be observed in the WiSLO images, demonstrating its utility as a screening device for retinal diseases.

The ability of the WiSLO to image through pseudophakia is shown in Figure 2b-d. In the United States, an estimated 20% of residents above age 50 are pseudophakic in at least one eye.(*39*) However, HFC images from pseudophakic patients often exhibit lower image quality, as reflections off the anterior surface of the intraocular lens can cause artifacts that obstruct retinal structures.(*40*) In the WiSLO system, the use of a cross-polarization glare rejection scheme counters these artifacts, and the resulting image quality is comparable to that of the healthy adult control. The WiSLO has demonstrated the ability to image through a wide range of lens conditions, allowing visualization of pathology that is relevant to telemedicine, including diabetic retinopathy (Figure 2, 4). Thus, the WiSLO is a promising alternative in telemedicine, where screening efficacy may be limited by the image quality from HFCs.

#### Contact mode

Based on the results of our study, the WiSLO can image both adults and pediatric subjects in contact mode (Figs. 3-5). The field of view is significantly larger in contact mode than in noncontact mode, and the contact mode can resolve vasculature across the entire 128-degree field of view (Fig. 3-5). If desired, the operator can tilt the probe off-axis to image beyond the fovea-centered view (Fig. 5). Additionally, the images from the WiSLO, whether noncontact or contact, can be acquired without pharmacological dilation at pupil sizes down to 1 mm in diameter. The smaller pupil requirement also relaxes the precision needed for alignment, enabling easier use by operators with varied experience.

The WiSLO is also capable of visualizing areas of retinal detachment, as shown in Figure 6. Detached areas appear dark, as the retina no longer lies on the confocal plane, while attached areas can still be imaged clearly. Thus, the WiSLO image can provide clinicians with an estimate of the location and extent of a retinal detachment. By adjusting the focus using the tunable lens, the WiSLO can image at slightly different depths, allowing for some visualization of vasculature within the detachment as well (Movie S2). This capability to visualize both detachment and vasculature across a wide field of view makes the WiSLO particularly suitable for ROP screening. By visualizing the retina in Zone II or III, WiSLO contact imaging may lead to early categorization and monitoring of ROP progression.

### Comparison to commercially available systems

#### WiSLO vs Pictor Plus

When compared to the Pictor Plus, the WiSLO in noncontact mode has clearer visualization of vasculature and fewer obstructions across the field of view (Figure 4), despite the imager training for a shorter period on the WiSLO. Although the fields of view are comparable, with the Pictor Plus at 40 degrees and the WiSLO at 46 degrees external scan angle, many of the Pictor Plus images have an inferior haze artifact that limits the information gleaned from that area. For pseudophakic subjects, the Pictor Plus also had more artifacts; note the superior lens reflection in Figure 4c and the inferonasal reflection in Figure 4d, both present in the Pictor Plus images but not in the WiSLO images. These artifacts can obscure potential pathological findings; for example, the retinoschisis in Figure 4b is partially obstructed by the inferior artifact.

The clinician grading results support the superior image quality of the WiSLO noncontact over the Pictor Plus. In all categories for side-by-side comparison, the WiSLO noncontact was favored in a statistically significant manner. The strong performance in clinical decision-making and vasculature visualization in supports the use of WiSLO noncontact in screening for diseases such as diabetic retinopathy, where monitoring slight changes in vasculature is essential (Table 4). When graded individually, the WiSLO noncontact significantly outperformed Pictor on overall quality, field of view, and vasculature after correction, and optic nerve and macula trended the same way (Table 2). For intergrader concordance, agreement for overall image quality of the WiSLO noncontact was quite high. Some anatomical features, such as optic nerve and macula, had less agreement, although the clinicians noted that they were unsure in their grading for these features, as they were unaccustomed to grading SLO images (Table 5).

Based on the Likert-scale questionnaire on subject comfort, subjects preferred the WiSLO in brightness and the Pictor Plus for closeness. When asked which system they would prefer to be imaged with, opinions were split, with five out of ten subjects preferring the WiSLO, four preferring the Pictor Plus, and one with no preference (Table 1). This suggests that the WiSLO, when used in noncontact mode, is not significantly more comfortable than current HFCs. In contact imaging, however, the “closeness” metric loses meaning, as any contact probe makes contact with the subject cornea by definition. Given that subjects vastly preferred the brightness of the WiSLO, it may be more comfortable than its HFC counterparts when used in contact imaging applications, such as neonatal examinations.

#### WiSLO vs RetCam

Although RetCam was not captured for adults, dilated pediatric subjects had RetCam images taken as part of their EUA. For nondilated eyes, the WiSLO was still able to capture images, but the RetCam captures were not as successful. In rapid screening environments, the WiSLO has a distinct advantage over RetCam, requiring no pharmacological dilation while also capturing widefield images.

Additionally, the RetCam images have many artifacts that obscure large portions of the retina. Image quality decreases significantly in the image periphery with haze artifacts, as seen in Figures 6 and 7, and vasculature is often not visible. In contrast, the WiSLO images clearly show vessels in the periphery, and while the sharpness of those vessels decreases slightly compared to the center retina, they are easily identifiable. This difference is particularly stark in Figure 7, as it is difficult to distinguish the vasculature from the background in peripheral areas of the retina for the RetCam images; meanwhile, vasculature in the WiSLO images can be traced to the full extent of the field of view. However, the RetCam was able to image total retinal detachment, while the WiSLO showed the detachment as a dark region with very little signal.

The contact grading results favor WiSLO over the RetCam directionally but are inconclusive at n = 6 subjects. Overall, the WiSLO contact demonstrated the greatest improvements over the RetCam in field of view and anatomy visualization when compared side-by-side (Table 4). Clinicians noted that in some areas of the WiSLO contact images, it was difficult to distinguish between floater shadowing versus intraretinal hemorrhage. However, when given the full WiSLO capture, they were able to gain more insight through the movement of the floaters. Of note, the clinicians stated that in some cases, the RetCam was preferred for clinical decision-making only because they were familiar with the color view—a deficiency of the WiSLO that may be mitigated as clinicians gain more experience interpreting SLO images. Intergrader concordance for overall image quality of the WiSLO contact was still quite high, supporting its future use as a reliable retinal imaging modality (Table 5).

### Polarization artifact and floaters

Interestingly, we found that some images showed a bowtie polarization artifact at the fovea (Fig. 6). This phenomenon is well-documented and arises from the form birefringence of Henle’s fiber layer.(*41–44*) When the retina is imaged with polarized light, the birefringent properties of the cornea and Henle’s fiber layer lead to a Maltese cross pattern.(*42, 44*) This artifact has been studied in other works as a measure of fixation and foveal location. In addition, the artifact is only present in subjects with an intact Henle’s fiber layer, and its prominence varies depending on factors such as corneal or lens abnormalities. As a biomarker for diabetic macular edema, the bowtie artifact has high specificity but poor sensitivity,(*44*) and other applications could be explored in the future.

During imaging sessions, we also observed that floaters appear as dark artifacts in the WiSLO images (Fig. 3). Floaters cast a shadow on the retina and can be seen drifting across the image during video playback of the capture (Movie S1). However, hemorrhages and other pathologies on the retina do not change position relative to retinal landmarks. The ability to image floaters presents an advantage in pediatric imaging, as children typically do not have the syneretic vitreous that can cause visible floaters. Thus, a dark, floater-like shadow in pediatric images could indicate more significant pathology that would warrant further investigation. In adults, floaters can significantly reduce quality of life.(*45*) While floaters are not seen as clearly in fundus photography or optical coherence tomography, they could be further analyzed with SLO. This could provide an objective measure for clinicians to assess the impact of floaters on a patient’s vision. Other groups have begun to explore this possibility, although there is still a limited amount of research in this area.(*46*)

### Limitations and future directions

Although the WiSLO system demonstrates feasibility for clinical use, we observed some limitations to the device throughout the imaging sessions. While the noncontact mode is less invasive for patients, it does require a very short working distance of 5 mm, beyond which the images are obscured by vignetting. The subject feedback from the Likert survey (Table 1) indicated that a larger working distance for noncontact imaging would improve subject comfort. Despite preferring the brightness of the WiSLO, several subjects still chose the Pictor Plus overall for comfort, suggesting that working distance is a significant factor in user experience. In future design iterations, the noncontact working distance could be improved by designing an interchangeable set of lenses, one for noncontact and one for contact imaging. Subjects also suggested adding a rubber cup to the tip of the probe to help with axial positioning and as another measure of security against making accidental contact with the cornea.

Imagers noted that the WiSLO probe was heavier than most commercial handheld retinal imaging systems, preventing them from imaging for extended periods of time. Although the WiSLO can capture images in under three minutes, less than the time for imager fatigue to set in, modifications to the optomechanical design could further reduce the strain on imagers. One method would be to execute a finite element analysis on the optomechanics to determine any extraneous material that can be removed while maintaining the structural integrity of the design. Additionally, the probe casing could be trimmed down further, reducing the bulk of the system.

The current image processing pipeline requires manual selection of reference frames and properly registered images, so clinicians have no way of seeing the processed images in real time. Ideally, the image processing pipeline would be automated so the processed image and video flythrough can automatically display on the monitor, streamlining the clinical integration of the WiSLO.

Small retinal exudates were not seen as clearly on the WiSLO compared to both the Pictor Plus and the RetCam. Fundus photography also provides color images, while the WiSLO images are grayscale, leading to a potential loss in information. These are inherent limitations to the SLO imaging modality and would need to be factored into consideration when choosing a retinal imaging system. True color SLO has previously been developed as a handheld imaging device(*35*) and could potentially be added to our widefield imaging system as well.

As a proof of principle study, the sample size was small. This limited the range of pathology that was imaged, and also resulted in an underpowered statistical analysis. Thus, definitive conclusions on the superiority of WiSLO over commercial fundus cameras, particularly in contact mode, are not supported statistically. Additionally, all pediatric subjects were imaged under general anesthesia, whereas clinical exams for basic screening would generally be conducted only with a topical anesthetic. While the adults tolerated the contact WiSLO very well, further testing is needed to evaluate pediatric response. A future clinical study with neonatal subjects would also be important in determining the feasibility of the WiSLO for ROP screening in particular. Overall, true clinical validation would require a larger study with extensive analysis of the impact of the WiSLO system on clinical decision-making.

## MATERIALS AND METHODS

### Study design

We conducted two clinical studies to demonstrate the feasibility of the WiSLO device, validating both noncontact and contact modes in a clinical environment. Both studies were approved by the Duke University Health System Institutional Review Board (Pro00111358) and conducted at the Duke Eye Center. Informed consent was obtained from all adult subjects and from a parent or legal guardian of all pediatric subjects. Optical power was limited to 1.45 mW, which is well within the Group 1 limits of ANSI Z80.36-2021. Before and after each imaging session, optical power was measured with a calibrated power meter and silicon photodiode power sensor (PM100D, S120VC, Thorlabs Inc., Newton, NJ).

#### Noncontact Study

For the noncontact study, we compared the WiSLO in noncontact mode to a commercial handheld, noncontact fundus camera (Pictor Plus, Volk Optical Inc., Mentor, OH). Ten adult subjects were recruited: five healthy controls and five subjects with pathology. Both eyes were imaged with both systems, and the system order was randomized. Subjects could be mydriatic or non-mydriatic and were imaged supine in the clinic. We obtained four captures per eye from the commercial fundus camera, as the camera captures only a single frame at a time. The best capture out of four was selected by the imager for grading and comparison. During each capture, subjects were instructed to fixate on the integrated fixation target in the camera. In contrast, the WiSLO captures continuously once scanning. During WiSLO imaging, subjects were instructed to fixate on the center of the spiral. After being imaged by both systems, subjects completed a Likert-scale questionnaire on system comfort.

#### Contact Study

For the contact study, we tested the feasibility of the WiSLO in contact mode for both adult and pediatric imaging (Figs. 5-7). Six healthy adult controls and six pediatric patients were imaged. The primary purpose in imaging adults was to evaluate the safety of the contact WiSLO system before pediatric imaging; thus, the adults were imaged with WiSLO alone. Adult subjects were non-mydriatic and imaged in one randomized eye while supine in a clinical area. Proparacaine was administered as an anesthetic, and lubricating gel eye drops (GenTeal Tears, Alcon Inc., Geneva, Switzerland) were used as a coupling fluid between the contact lens and cornea. After the imaging session, subjects responded to a Likert-scale questionnaire on system comfort.

Pediatric imaging occurred during Examination Under Anesthesia (EUA), and a lid speculum was used to keep the eyelid open. Pediatric subjects were imaged in both eyes and could be either mydriatic or non-mydriatic, depending on requirements of their routine clinical care. WiSLO capture time was limited to less than three minutes during the EUA. The contact imaging lens was cleaned after each imaging session using Tristel OPH (Tristel Inc., Boston, MA), an FDA-cleared high-level disinfectant foam. RetCam (RetCam Envision, Natus Sensory Inc., Schaumberg, IL) images were captured as part of the EUA standard of care and used for comparison against the WiSLO contact images.

### System overview

An overview of the WiSLO system is shown in Figure 1. The WiSLO engine and computer are both contained in a single chassis which is then mounted onto a computer cart. A tether containing optical fibers and electrical cables connects the cart to a handheld probe. In the following sections, we discuss the details of the optical design, mechanical design, and image acquisition process.

### Optical design

The WiSLO design follows a standard cSLO configuration as outlined by LaRocca et al.(*47*) The design was optimized to achieve widefield imaging while minimizing the weight, volume, and footprint of the handpiece for improved ergonomics.

To mitigate glare from both system optics and the subject’s cornea, the system employs a polarization-based glare rejection scheme. The sample is illuminated with one linear polarization, while the detection arm is only sensitive to the orthogonal linear polarization state. This effectively rejects any light whose polarization state has not been changed by the birefringent tissues of the eye, such as internal specular reflections and reflections off of the anterior cornea. Despite some loss of signal, this technique is preferred over circular polarization-based techniques, which cannot reject reflections downstream of the quarter waveplate, especially the cornea.

The system employs a superluminescent diode (SLD) light source operating at 780 nm +/- 15 nm (Superlum Diodes Ltd., Cork, Ireland) and coupled to a single-mode fiber (SMF). To ensure a stable light output, the SMF is run through a fiber-based polarization controller before directing the output to a polarization-maintaining (PM) fiber (P3-780PM-FC-5, Thorlabs Inc., Newton, NJ), which runs through the tether into the probe. The polarization controller is adjusted to maximize the proportion of light in the slow axis of the PM fiber. This ensures that the polarization state of the light in the fiber is not altered by stress-induced birefringence in the fiber as the handpiece is moved.

In the probe, light emerging from the PM fiber is collimated by an achromatic doublet collimator (f=12.7 mm, AC064-013-B, Thorlabs Inc., Newton, NJ) before being directed towards a polarizing beamsplitter (PBS) (49-870, Edmund Optics Inc., Barrington, NJ). The PM fiber is rotated to align the slow axis of the fiber to the P-polarization (transmission) axis of the PBS. The beam then passes through an electrically tunable liquid lens (EL-3-10, Optotune AG, Dietikon, Switzerland), used to compensate for subject refractive error, before reaching a pair of offset galvanometer scanners (Saturn 1B, Pangolin Laser Systems Inc., Sanford, FL).

A custom optical relay then images the galvanometers into the patient pupil. This relay consists of eight custom spherical singlet lenses, optimized to compensate for aberrations while minimizing the potential for back-reflection into the system (Figure S1). The final element is a contact lens made with N-BK7, a biocompatible borosilicate crown; the distal surface was left uncoated to ensure biocompatibility. The contact lens is housed in a biocompatible, surgical-grade, stainless steel ring and affixed with a biocompatible epoxy.

Light returning from the retina passes back through the system optics before reaching the PBS. The portion of the returning light that is polarized orthogonal to the incident light is then directed by the PBS towards an achromatic collection lens (f = 50.0 mm, AC127-050-B, Thorlabs Inc., Newton, NJ) before being collected by a 50 µm multimode fiber (MMF), which also serves as the confocal pinhole. The combination of collection lens focal length and MMF diameter can be modified to alter the pinhole to Airy disc ratio (TDL)^37^; we selected this particular combination, which results in a TDL of 1.56, after experimentally observing the optimal tradeoff between throughput and axial sectioning.

The optical design achieves a 22.5 µm diffraction-limited lateral resolution across all scan angles, as defined by the Airy disk radius. Beam diameter at the pupil is approximately 0.65 mm on-axis and 0.9 mm at the maximum scan angle. The system was designed using the Goncharov and Dainty 30S eye model, which is expected to scale for pediatric eyes.(*48*) Optical performance is summarized in the spot diagrams shown in Figure 1b.

To measure the field of view of the WiSLO in practice, the external scan angle was first measured by imaging a grid at a known distance and extracting the size of the scan pattern from the grid image. The resulting external scan angle was measured to be 95 degrees. For noncontact imaging, with a working distance of 5 mm, the scanning pivot image is located in front of the eye, causing larger angles to be clipped by the pupil. Thus, the scan angle was limited to 46 degrees, which was experimentally found to avoid vignetting.

To determine the eye angle, we modeled the system in OpticStudio (Zemax, Kirkland, WA) such that the SLO scan pivot was imaged into the pupil of the subject eye, using the same 30S eye model.(*48*) The arclength of the scan as computed in Zemax was then used to calculate the eye angle using the radius of curvature of the eye model, which was 12mm. From this model, we found the eye angle field of view to 128 degrees for contact imaging and 64 degrees for noncontact imaging. While not necessarily applicable in neonatal imaging, a noncontact cSLO device has use in other clinical environments, such as imaging subjects that are supine or physically incapable of using a chinrest setup; therefore, we investigated the WiSLO in both contact and noncontact modes.

### Engine design

The WiSLO system engine was designed following the configuration outlined by Wei et al.(*49*) and is shown in Figure 1a. Custom mounts were designed in SolidWorks (Dassault Systèmes SolidWorks Corp., Concord, MA) to attach the requisite parts directly in the same case used for the computer (Define 7, Fractal Design, Västra Frölunda, Sweden). Backscattered light is detected by a photomultiplier tube (PMT) (H10721-20, Hamamatsu, Shizuoka-ken, Japan) and undergoes current-to-voltage conversion via a transimpedance amplifier (C9999-01, Hamamatsu, Shizuoka-ken, Japan). The signal is then anti-alias filtered by a 2.5 MHz lowpass filter and digitized at 10 MHz using an ATS 9120 PCIe A/D card (Alazar Technologies Inc, Pointe-Claire, Canada). The X-Y galvanometer position signals are digitized using a PCIe 6363 data acquisition card (National Instruments, Austin, TX) at 200 kHz. Both the backscattered signal and the galvanometer position signals are used for real-time image reconstruction. Custom C++ software displays a clinical user interface with start/stop controls, saving controls, focus adjustment, and real-time image display on the monitor.

### Optomechanical design and form factor

A challenge in designing handheld cSLO systems is maintaining alignment between the illumination and collection arms. We addressed this issue through a custom optomechanical design with precision-machined components (Fig. 1c). The optomechanics of the WiSLO were designed in SolidWorks and machined from aluminum. Precise positioning of each optical component was achieved using a pin-and-slot method. The illumination arm was fixed in position, with the tunable lens compensating for any residual collimation error. To adjust the pinhole position, the collection arm incorporated three translational degrees of freedom in x, y, and z. For adjustment in the z-axis, the collection lens was secured in an off-the-shelf lens tube, and a custom holder was designed to allow translational movement of the lens tube. An X-Y translational mount (MCXY05, Thorlabs Inc., Newton, NJ) was used to hold the collection fiber, thus allowing fine control over the X-Y position of the pinhole.

An outer casing was 3D-printed out of polylactic acid (PLA) plastic on a commercial fused deposition modeling printer (X1-Carbon, Bambu Lab, Austin, TX) (Fig. 1c). The casing was designed to minimize movement of the cables and prevent excess strain on the optical fibers. Additional strain relief was provided by a stainless steel spring at the exit point of the cables. The computer case was secured within a bracket, and the probe was seated on top of the case in a custom 3D-printed mount (Fig. 1d).

### Image acquisition and analysis (hybrid spiral, reconstruction, analysis)

#### Hybrid Spiral Scan Pattern

The retina was scanned in a hybrid spiral scan pattern first described by Wei et al.(*49*) A constant angular velocity (CAV) spiral and a constant linear velocity (CLV) spiral are combined piecewise, with a CAV spiral at the center of the scan transitioning to CLV at a critical radius. The scan pattern is dictated by the slew rate limit and bandwidth limit of the galvanometers, as well as the intended field-of-view and scan density. For clinical imaging, the system imaged at 5.87 fps in noncontact mode and 5.28 fps in contact mode.

We have previously shown that a spiral scan pattern can act as a fixation target, significantly reducing subject eye motion when compared to a raster scan pattern with no fixation target(*50*). Given the size limitations of a handheld system, a fixation component would add unacceptable bulk and weight; thus, we decided to use the hybrid spiral pattern and remove the need for a separate fixation component.

#### Image Reconstruction

Image reconstruction followed the process outlined in Wei et al.(*49*) To summarize, the backscattered retinal signal was first filtered and amplified before being digitized at 10 MHz. The galvanometer X-Y position signals were also digitized at 200 kHz, and a 2D-point cloud mapping each galvo X-Y position to a backscattered retinal signal value was generated. Using this point cloud, the image was rasterized through an inverse distance weighting (IDW) interpolation algorithm, whereby the output value of each pixel was determined by a weighted average of the neighboring samples. This reconstruction executed in real-time, and images were exported at a resolution of 1200 pixels by 1200 pixels.

#### Image Processing

Each WiSLO capture was displayed as both a video flythrough and a single processed frame. For the video, frames were only reconstructed using the IDW algorithm, with no additional post-processing applied. The resulting video mimicked the image feedback during live captures. Single frames were processed according to the pipeline shown in Figure S2. First, images were registered via a ring-based registration algorithm we have described previously.(*50*) The algorithm is analogous to strip-based registration, first developed by Dubra et al.(*51*), where images are split along the slow scanning axis, and the resulting “strips” are individually registered to account for motion within a frame. Hence, for spiral-scanned images, the radial axis is slow, and the image is split into rings. Each ring is independently and rigidly registered to a manually chosen reference. Within a single registered frame, there may be areas of missing data due to a difference in motion relative to the reference between the rings. These areas are “filled in” with the underlying reference image.

Following registration, seven registered frames were manually selected and averaged, and contrast adjustment was performed. All post-processing was conducted in MATLAB R2023b. In the future, this pipeline may be automated by adding a quantitative image quality metric to identify poorly registered frames, such as a minimum threshold for vasculature overlap.

### Statistical analysis

This proof-of-concept study was designed primarily to evaluate the feasibility of WiSLO for retinal imaging and screening. Each image was graded independently by two clinicians on a four-level ordinal scale (Excellent, Acceptable, Poor, Ungradable) for overall image quality, field of view, and visualization of the optic nerve, macula, and vasculature. Where a structure was not visualized, it was graded Ungradable. Discrepancies between graders were resolved by a third clinician, and adjudicated grades were used for all comparisons between devices. For each device and domain, we report the number and percentage of eyes in each grade and the proportion graded Acceptable or better, with exact Clopper-Pearson 95% confidence intervals. Comparisons between devices used eyes imaged with both devices (noncontact: 20 eyes from 10 subjects; contact: 11 eyes from 6 subjects). Eyes from the adult safety cohort in contact imaging and one pediatric eye in which RetCam imaging was not attempted were excluded from the comparison and are reported descriptively. Grades were scored ordinally (Excellent = 3, Acceptable = 2, Poor = 1, Ungradable = 0). To account for correlation between fellow eyes, paired differences (WiSLO minus comparator) were averaged within each subject, and the subject was the unit of analysis. Subject-level differences were compared with the two-sided Wilcoxon signed-rank test, using the exact permutation distribution with midranks for ties. P values were adjusted for the five grading domains within each device comparison using the Holm method (*52*), and adjusted P < 0.05 was considered significant. Agreement between the two graders before adjudication was summarized as percent exact agreement and linearly weighted Cohen’s κ (*53*). Gwet’s AC2 (*54*) with linear weights was used in cases where Cohen’s κ was not estimable. Confidence intervals for κ were obtained by a bootstrap resampling subjects (2,000 replicates). In side-by-side comparisons, the proportion of decisions favoring WiSLO among decisions expressing a preference was compared with 50% using a two-sided exact binomial test. Analyses were performed in Python 3 with SciPy 1.18.1 and statsmodels 0.15.0. Exploratory findings were interpreted cautiously in view of the sample size and multiple outcomes.

## CONCLUSION

In this work, we show the WiSLO, a widefield, handheld, confocal scanning laser ophthalmoscope capable of imaging in both contact and noncontact modes to attain 128- and 64-degree fields of view, respectively. This system enables high-contrast retinal imaging without pharmacologic pupil dilation and maintains performance across a range of clinically relevant conditions, including small pupil sizes, cataract, and pseudophakia. Through pilot studies in adult and pediatric populations, we demonstrate the feasibility of WiSLO in real clinical environments. We also compare the WiSLO to commercial handheld fundus cameras and note the advantages of the WiSLO in image quality and fewer artifacts. These results support handheld cSLO as a promising platform for accessible, high-quality retinal screening, with potential applications in telemedicine, pediatric care, and other point-of-care settings.

## List of Supplementary Materials

*Results*

Movies S1 to S3
*Materials and Methods*

Fig S1 and S2

## Data Availability

All data produced in the present study are available upon reasonable request to the authors.

## Acknowledgments

This manuscript is dedicated in memory of our dear friend and mentor, Joseph Izatt. The authors would also like to thank Michelle McCall for her invaluable support throughout this project.

## Funding

National Institutes of Health grant R21EY036545

National Institutes of Health grant R21EY033515

## Author contributions

Conceptualization: AHD, CYL, CAT

Methodology: FW, CV, AHD, CYL, AN, JSF, RT, ASL

Investigation: CYL

Software: FW, CYL

Visualization: CYL

Supervision: AHD, XC, CAT

Project administration: DTV, NS, RI, SFA

Funding acquisition: AHD, CAT, XC

Writing – original draft: CYL, AN, AHD Writing – review & editing: CYL, AHD

## Competing interests

CV is an owner of, employee of and has patents with Theia Imaging; CAT has received research grants from Carl Zeiss Meditec, is a consultant for EMMES, and is an owner of, consultant with and has patents with Theia Imaging; AHD has patents with Leica Microsystems, is an owner of, employee of and has patents with Theia Imaging; no other relationships or activities that could appear to have influenced the submitted work.

## Data and materials availability

All data produced in this study are available upon reasonable request to the authors.

## Notes

### Competing Interest Statement

All authors have completed the ICMJE uniform disclosure form and declare: no support from any organization for the submitted work; CV is an owner of, employee of and has patents with Theia Imaging; CAT has received research grants from Carl Zeiss Meditec, is a consultant for EMMES, and is an owner of, consultant with and has patents with Theia Imaging; AHD has patents with Leica Microsystems, is an owner of, employee of and has patents with Theia Imaging; no other relationships or activities that could appear to have influenced the submitted work.

### Author Declarations

The IRB of the Duke University Health System gave ethical approval for this work.

## References and Notes

1. D. S. Fong, Retinopathy in diabetes. Diabetes care 27, 84–87 (2004).

2. N. Cheung, P. Mitchell, T. Y. Wong, Diabetic retinopathy. The Lancet 376, 124–136 (2010).

3. R. Lee, T. Y. Wong, C. Sabanayagam, Epidemiology of diabetic retinopathy, diabetic macular edema and related vision loss. Eye and Vision 2, 17–17 (2015).

4. F. L. Ferris, M. D. Davis, L. M. Aiello, A. J. J. Wood, Ed. Treatment of Diabetic Retinopathy. New England Journal of Medicine 341, 667–678 (1999).

5. F. L. Ferris, How effective are treatments for diabetic retinopathy? Jama 269, 1290–1291 (1993).

6. G. W. Blankenship, Fifteen-year Argon Laser and Xenon Photocoagulation Results of Bascom Palmer Eye Institute’s Patients Participating in the Diabetic Retinopathy Study. Ophthalmology 98, 125–128 (1991).

7. C. Fathy, in Seminars in ophthalmology, (Taylor & Francis, 2016).

8. S. Garg, R. M. Davis, Diabetic retinopathy screening update. Clinical diabetes 27, 140–145 (2009).

9. Q. Shi, Racial disparity of eye examinations among the US working-age population with diabetes: 2002–2009. Diabetes Care 37, 1321–1328 (2014).

10. B. D. Mukamel, Barriers to compliance with screening guidelines for diabetic retinopathy. Ophthalmic Epidemiology 6, 61–72 (1999).

11. C. R. Sheppler, Predicting Adherence to Diabetic Eye Examinations. Ophthalmology 121, 1212–1219 (2014).

12. P. A. Newcomb, R. Klein, Factors associated with compliance following diabetic eye screening. Journal of Diabetic Complications 4, 8–14 (1990).

13. M. E. Hartnett, J. S. Penn, Mechanisms and Management of Retinopathy of Prematurity. New England Journal of Medicine 367, 2515–2526 (2012).

14. A. Hellström, L. E. Smith, O. Dammann, Retinopathy of prematurity. The Lancet 382, 1445– 1457 (2013).

15. S. L. Mansberger, Long-term comparative effectiveness of telemedicine in providing diabetic retinopathy screening examinations: A randomized clinical trial. JAMA Ophthalmology 133, 518–525 (2015).

16. Z. Li, Telemedicine-based digital retinal imaging vs standard ophthalmologic evaluation for the assessment of diabetic retinopathy. Connecticut medicine 76, 85–90 (2012).

17. J. Cuadros, G. Bresnick, EyePACS: an adaptable telemedicine system for diabetic retinopathy screening. Journal of diabetes science and technology 3, 509–516 (2009).

18. M. D. Abramoff, M. S. Suttorp-Schulten, Web-based screening for diabetic retinopathy in a primary care population: the EyeCheck project. Telemedicine Journal & e-Health 11, 668–674 (2005).

19. S. J. M., Sensitivity and specificity of digital retinal images in grading diabetic retinopathy. Acta Ophthalmologica Scandinavica 82, 126–130 (2004).

20. K. Yogesan, Telemedicine Screening of Diabetic Retinopathy Using a Hand-Held Fundus Camera. Telemedicine Journal 6, 219–223 (2000).

21. A. Matimba, Tele-ophthalmology: Opportunities for improving diabetes eye care in resource-and specialist-limited Sub-Saharan African countries. Journal of Telemedicine and Telecare 22, 311–316 (2015).

22. W. Zhang, Screening for Diabetic Retinopathy Using a Portable, Noncontact, Nonmydriatic Handheld Retinal Camera. Journal of Diabetes Science and Technology 11, 128–134 (2016).

23. G. Quellec, Suitability of a Low-Cost, Handheld, Nonmydriatic Retinograph for Diabetic Retinopathy Diagnosis (Translational Vision Science & Technology, 2016).

24. Allvar Gullstrand, Neue methoden der reflexlosen ophthalmoskopie. Berichte Deutsche Ophthalmologische Gesellschaft 36, 326 (1910).

25. K. C. Wade, M. Pistilli, A. Baumritter, K. Karp, A. Gong, A. R. Kemper, G. S. Ying, G. Quinn, Safety of Retinopathy of Prematurity Examination and Imaging in Premature Infants. J Pediatr 167, 994–1000.e2 (2015).

26. C. A. Dhaliwal, E. Wright, N. McIntosh, K. Dhaliwal, B. W. Fleck, Pain in neonates during screening for retinopathy of prematurity using binocular indirect ophthalmoscopy and wide-field digital retinal imaging: a randomised comparison. Arch Dis Child Fetal Neonatal Ed 95, F146–8 (2010).

27. M. T. Moral-Pumarega, S. Caserío-Carbonero, J. De-La-Cruz-Bértolo, P. Tejada-Palacios, D. Lora-Pablos, C. R. Pallás-Alonso, Pain and stress assessment after retinopathy of prematurity screening examination: indirect ophthalmoscopy versus digital retinal imaging. BMC Pediatr 12, 132 (2012).

28. A. N. Mukherjee, P. Watts, H. Al-Madfai, B. Manoj, D. Roberts, Impact of retinopathy of prematurity screening examination on cardiorespiratory indices: a comparison of indirect ophthalmoscopy and retcam imaging. Ophthalmology 113, 1547–1552 (2006).

29. M. D. Nist, T. M. Harrison, D. K. Steward, The biological embedding of neonatal stress exposure: A conceptual model describing the mechanisms of stress-induced neurodevelopmental impairment in preterm infants. Res Nurs Health 42, 61–71 (2019).

30. G. C. Smith, J. Gutovich, C. Smyser, R. Pineda, C. Newnham, T. H. Tjoeng, C. Vavasseur, M. Wallendorf, J. Neil, T. Inder, Neonatal intensive care unit stress is associated with brain development in preterm infants. Ann Neurol 70, 541–9 (2011).

31. E. G. Duerden, R. E. Grunau, T. Guo, J. Foong, A. Pearson, S. Au-Young, R. Lavoie, M. M. Chakravarty, V. Chau, A. Synnes, S. P. Miller, Early Procedural Pain Is Associated with Regionally-Specific Alterations in Thalamic Development in Preterm Neonates. J Neurosci 38, 878–886 (2018).

32. C. Mangalesh S, Sarin, N, McGeehan, B, Prakalapakorn, SG, Tran-Viet, D, Cotten, CM, Freedman, SF, Maguire, MG, Toth, Preterm infant stress during handheld optical coherence tomography versus binocular indirect ophthalmoscopy examination for retinopathy of prematurity. JAMA Ophthalmology 139, 567–574 (2021).

33. K. R. Seely, K. L. Wang, V. Tai, S. G. Prakalapakorn, S. J. Chiu, C. Viehland, S. Grace, J. A. Izatt, S. F. Freedman, C. A. Toth, Auto-Processed Retinal Vessel Shadow View Images From Bedside Optical Coherence Tomography to Evaluate Plus Disease in Retinopathy of Prematurity. Transl Vis Sci Technol 9, 16 (2020).

34. S. Mangalesh, B. McGeehan, V. Tai, X. Chen, D. Tran-Viet, L. Vajzovic, C. Viehland, J. A. Izatt, C. M. Cotten, S. F. Freedman, M. G. Maguire, C. A. Toth, Macular OCT Characteristics at 36 Weeks’ Postmenstrual Age in Infants Examined for Retinopathy of Prematurity. Ophthalmol Retina (2020), doi:10.1016/j.oret.2020.09.004.

35. F. LaRocca, True color scanning laser ophthalmoscopy and optical coherence tomography handheld probe. Biomedical Optics Express 5, 3204–3216 (2014).

36. S. H. Chavala, S. Farsiu, R. Maldonado, D. K. Wallace, S. F. Freedman, C. A. Toth, Insights into Advanced Retinopathy of Prematurity Using Handheld Spectral Domain Optical Coherence Tomography Imaging. Ophthalmology 116, 2448–2456 (2009).

37. Understanding the relationship between visual-angle and eye-angle for reliable determination of the field-of-view in ultra-wide field fundus photography (available at https://opg.optica.org/boe/fulltext.cfm?uri=boe-12-10-6651).

38. M. Sen, C. L. Shields, S. G. Honavar, J. A. Shields, Coats disease: An overview of classification, management and outcomes. Indian J Ophthalmol 67, 763–771 (2019).

39. E. A. Erie, D. O. Hodge, M. A. Mahr, Prevalence of Pseudophakia: A U.S. Population-Based Study. J Cataract Refract Surg 48, 717–722 (2022).

40. T.-Y. Chan, J.-H. Wang, N. Chen, C.-J. Chiu, The Assessment of Retinal Image Quality Using a Non-Mydriatic Fundus Camera in a Teleophthalmologic Platform. Diagnostics (Basel) 14, 1543 (2024).

41. H. Bagga, D. S. Greenfield, R. W. Knighton, Scanning laser polarimetry with variable corneal compensation: identification and correction for corneal birefringence in eyes with macular disease. Invest Ophthalmol Vis Sci 44, 1969–1976 (2003).

42. D. A. VanNasdale, A. E. Elsner, A. Weber, M. Miura, B. P. Haggerty, Determination of foveal location using scanning laser polarimetry. Journal of Vision 9, 21 (2009).

43. J. A. Papay, A. E. Elsner, Near-infrared polarimetric imaging and changes associated with normative aging. J Opt Soc Am A Opt Image Sci Vis 35, 1487–1495 (2018).

44. R. S. Ajlan, L. R. Barnard, M. A. Mainster, NONCONFOCAL ULTRA-WIDEFIELD SCANNING LASER OPHTHALMOSCOPY. Retina 40, 1374–1378 (2020).

45. J. Sebag, Floaters and the Quality of Life. American Journal of Ophthalmology 152, 3–4.e1 (2011).

46. G. Garcia-Aguirre, A. Henaine-Berra, G. Salcedo-Villanueva, Visualization and Grading of Vitreous Floaters Using Dynamic Ultra-Widefield Infrared Confocal Scanning Laser Ophthalmoscopy: A Pilot Study. J Clin Med 11, 5502 (2022).

47. F. LaRocca, A.-H. Dhalla, M. P. Kelly, S. Farsiu, J. A. Izatt, Optimization of confocal scanning laser ophthalmoscope design. JBO 18, 076015 (2013).

48. A. V. Goncharov, C. Dainty, Wide-field schematic eye models with gradient-index lens. J. Opt. Soc. Am. A, JOSAA 24, 2157–2174 (2007).

49. F. Wei, K. Hagan, C. Viehland, Y. K. Tao, A. N. Kuo, J. A. Izatt, A.-H. Dhalla, Hybrid spiral scanning in a double-clad fiber-based handheld confocal scanning light ophthalmoscope. Biomed. Opt. Express, BOE 14, 5162–5181 (2023).

50. F. Wei, C. Y. Li, K. Hagan, S. S. Stinnett, A. N. Kuo, J. A. Izatt, A.-H. Dhalla, Spiral scanning improves subject fixation in widefield retinal imaging. Opt. Lett., OL 49, 2489–2492 (2024).

51. A. Dubra, Z. Harvey, in Biomedical Image Registration, B. Fischer, B. M. Dawant, C. Lorenz, Eds. (Springer, Berlin, Heidelberg, 2010), pp. 60–71.

52. S. Holm, A Simple Sequentially Rejective Multiple Test Procedure. Scandinavian Journal of Statistics 6, 65–70 (1979).

53. J. Cohen, Weighted kappa: Nominal scale agreement provision for scaled disagreement or partial credit. Psychological Bulletin 70, 213–220 (1968).

54. K. L. Gwet, Computing inter-rater reliability and its variance in the presence of high agreement. British Journal of Mathematical and Statistical Psychology 61, 29–48 (2008).

