## Supplementary Materials for "Widefield handheld confocal scanning laser ophthalmoscopy for retinal disease screening"

### Results

Three videos are provided, each demonstrating a particular feature of the WiSLO. Videos show raw WiSLO capture data. Longer videos are cropped to highlight timeframes of interest.

**Movie S1:** Phakic clear, healthy adult subject in their forties imaged using the WiSLO in contact mode with pupil diameter = 4.5 mm. The video playback captures floaters moving within the vitreous while the retina remains static.

**Movie S2:** Phakic clear, pediatric subject with total retinal detachment status post repair and history of retinopathy of prematurity imaged using the WiSLO in contact mode. Pupil diameter = 8 mm. A scleral buckle can be seen in the peripheral field of view. Focus adjustment throughout the imaging session allowed for clear visualization of the attached retina. Faint vasculature can also be seen in the detached portion, although there is much less signal overall.

**Movie S3:** Phakic clear, pediatric subject with Coat’s Disease imaged with the WiSLO in contact mode. Pupil diameter = 9 mm. The imager was instructed to aim the probe in all directions to try and capture the extent of vascular retina.

### Materials and Methods

**Optical design.** A diagram of the optical design is shown below (Figure S1) as modeled in Optic Studio (Zemax, Kirkland, WA). The Goncharov and Dainty 30S eye model was used to represent the eye. Although the system was initially designed for contact imaging, as seen in the optical design, we found empirically that noncontact imaging was also possible.

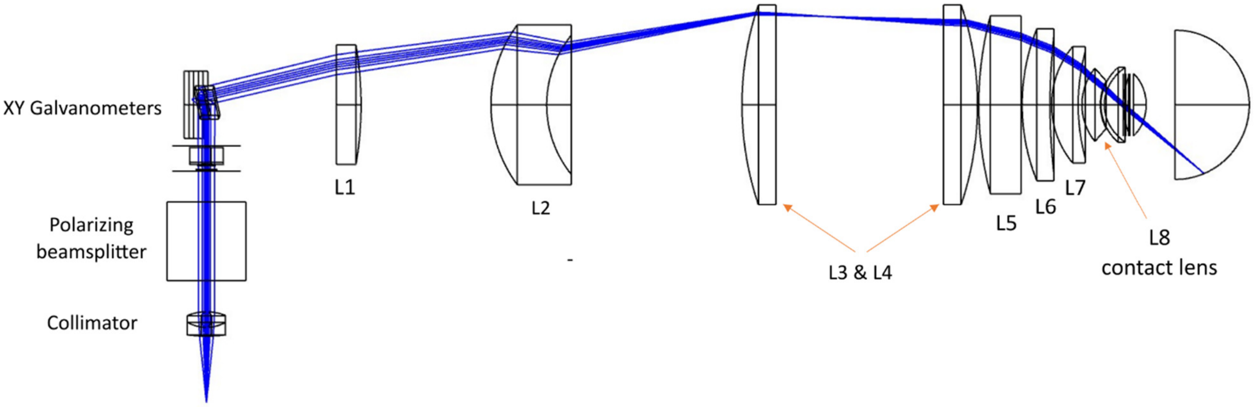



**Figure S1.** Optical design of the WiSLO system highlighting the custom relay.

**Image processing pipeline:** The image processing pipeline is outlined in Figure S2 below.

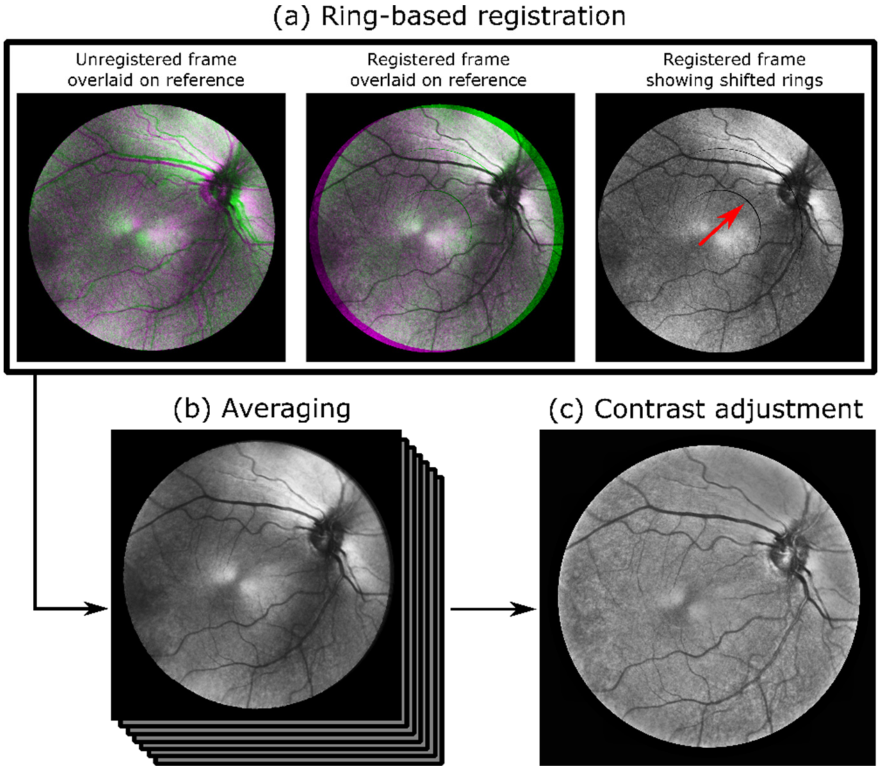



**Figure S2.** WiSLO image processing pipeline. **(a)** The images were registered with a ring-based registration algorithm. The reference frame is shown in green, and the current frame is shown in magenta. Overlapping areas appear as gray. Successful registration is demonstrated by the increase in overlapping vasculature between the current and reference frames, as shown in the middle panel of (a). The registered image may have crescent-shaped areas of missing data, as indicated by the red arrow in the left panel of (a), due to differences in translation amount between rings. **(b)** Seven frames were averaged, and **(c)** the result was contrast-adjusted via histogram equalization, background flattening, and local brightening in MATLAB R2023b.
